# When Breathing Loses Its Rhythm: Exercise Unmasks Ventilatory Instability After Stroke

**DOI:** 10.64898/2026.12.11.26370289

**Authors:** A Engler, ED Vidoni, ES Vetter, ALE Butenas, AR Opotowsky, SA Billinger

## Abstract

**Background:** Exercise oscillatory ventilation (EOV) is a manifestation of ventilatory instability associated with adverse clinical outcomes in heart failure. Clinical and preclinical evidence suggests that stroke can disrupt respiratory regulation. However, the temporal characteristics of ventilation during exercise after stroke remain poorly understood. We sought to identify and characterize patterns of oscillatory breathing (OB) during exercise after stroke and describe accompanying clinical, physiological, and functional characteristics.

**Methods:** This secondary analysis included raw breath-by-breath data from baseline graded exercise testing in 48 individuals with chronic stroke enrolled in a multicenter randomized clinical trial. Three investigators, blinded to one another’s ratings, independently evaluated ventilatory tracings obtained during symptom-limited graded treadmill exercise testing. Ventilatory patterns were classified as no OB, intermediate OB, or EOV based on agreement between at least two investigators. Characteristics across groups were examined using descriptive statistics.

**Results:** OB was identified in 16 participants (33.3%), including 8 with intermediate OB and 8 with EOV. No participants had documented heart failure. Among participants with available lesion location data (n=45), cortical involvement was more frequent in those with OB than without OB (80.0% versus 36.7%). Peak oxygen uptake and peak ventilatory measures were generally comparable, but participants with EOV exhibited poor ventilatory efficiency, while those with intermediate OB and EOV demonstrated lower mean walking capacity than those without OB. At one site, deaths occurred in 2 of 4 participants with EOV.

**Conclusions:** Oscillatory breathing during exercise was identified in one-third of individuals with chronic stroke, including ventilatory patterns consistent with EOV in the absence of documented heart failure. These findings extend preclinical observations of respiratory dysfunction after stroke to the clinical exercise setting. Whether ventilatory instability represents an underrecognized consequence of neurological injury with implications for exercise tolerance, stroke rehabilitation, and walking function warrants further investigation.

## INTRODUCTION

Cardiorespiratory fitness is markedly reduced after stroke^1^ compared with age- and sex-matched peers.^2,3^ Cardiopulmonary exercise testing provides an opportunity to examine not only cardiorespiratory fitness, but also the dynamic cardiovascular and ventilatory responses to increasing physiological demand. Respiratory abnormalities after stroke have been recognized for decades.^4-7^ During exercise, individuals following stroke may demonstrate lower tidal volume (Vt) and minute ventilation (VE) at peak effort compared to adults without stroke.^5,7^ Importantly, these abnormalities may not be fully characterized by examining peak or average exercise testing values alone. Previous work from our group demonstrated that individuals with stroke achieved similar VE during submaximal exercise to adults without stroke, despite lower Vt. ^7^ However, our data showed that adults with stroke exhibited a higher respiratory rate to maintain VE. Emerging evidence suggests that stroke may disrupt the regulation of breathing, resulting in increased respiratory variability and periodic breathing in an experimental animal model.^8^ Together, these observations suggest that conventional summary measures alone may not fully characterize the ventilatory response to exercise after stroke. While previous work has largely focused on the magnitude of the ventilatory response, considerably less is known about its temporal patterns and efficiency during exercise after stroke.

One distinct manifestation of ventilatory instability is oscillatory breathing (OB), characterized by cyclic waxing and waning of ventilation.^9^ During exercise, OB has been studied most extensively in heart failure, where it is often referred to as exercise oscillatory ventilation (EOV) and has been associated with ventilatory inefficiency and adverse clinical outcomes.^10^ Whether OB occurs during exercise in individuals following stroke and, if present, how these ventilatory patterns manifest remain largely unknown. The purpose of this study was to investigate OB during aerobic exercise in individuals with chronic stroke. Specifically, we sought to: 1) determine the occurrence and characterize the patterns of OB during exercise and 2) explore physiological, functional, and clinical characteristics across ventilatory pattern classifications.

## METHODS

### Study Design and Participants

This study was a secondary analysis of baseline graded exercise testing data collected during the HIT-Stroke trial (ClinicalTrials.gov, NCT03760016), a multicenter, single-blind randomized clinical trial comparing high-intensity interval training with moderate-intensity aerobic training for improving walking capacity in individuals with chronic stroke. The parent trial was conducted at the University of Cincinnati, University of Delaware, and University of Kansas Medical Center between January 2019 and April 2022. The present analysis included participants from all 3 sites for whom graded exercise testing data were available. The study design, eligibility criteria, and primary trial results have been previously reported.^11,12^ The parent trial was approved by the University of Cincinnati Institutional Review Board, and all participants provided written informed consent prior to participation.

Participants were 40–80 years of age and had experienced a single stroke 6 months to 5 years prior to enrollment. Additional eligibility criteria included a self-selected walking speed ≤1.0 m·s^-1^, the ability to walk 10 m overground without continuous physical assistance, the ability to walk for at least 3 minutes on a treadmill at ≥0.13 m·s^-1^ (0.3 mph), and stable cardiovascular status. Detailed inclusion and exclusion criteria have been previously reported.^11,12^

### Graded Exercise Testing

Participants completed a symptom-limited graded exercise test on a motorized treadmill with continuous 12-lead electrocardiographic monitoring and expired gas analysis using a metabolic cart.^12^ The treadmill protocol began with a seated rest period for 3 minutes, the participant was asked to stand and then walk at 0.3 mph for 3 minutes, after which speed increased by 0.1 mph every 30 seconds. Treadmill grade remained at 0% unless a speed of 3.5 mph was achieved, after which, grade increased by 0.5% every 30 seconds while speed remained constant. Ventilatory efficiency was assessed using the slope of the relationship between VE and carbon dioxide production (VE/VCO₂ slope) across the entire exercise period.

### Identification of Oscillatory Breathing

Data were reviewed for completeness and adequate signal quality before assessment of ventilatory patterns. Breath-by-breath ventilatory data were averaged using 10-second bins with a centered time stamp.^13^ The resulting data were plotted at rest and across the duration of the exercise test to visualize temporal changes in VE. Each ventilatory tracing was independently evaluated by three investigators who were blinded to participant characteristics, physiological and functional outcomes, and one another’s classifications. Classification criteria for EOV were adapted from previously published definitions in individuals with heart failure. Participants were classified into one of three groups according to the following criteria: (1) EOV, characterized by oscillations in VE with an amplitude >5 L·min^-1^,^14^ a cycle duration >30 seconds,^15^ and persistence for >60% of the exercise test^16^; (2) intermediate OB, characterized by “discernible ventilatory oscillations of inadequate duration or amplitude”^17^ to meet the criteria for EOV; and (3) no OB, characterized by the absence of a discernible OB pattern during exercise. Final classification was determined by agreement between two of the three reviewers. Temporal patterns of oxygen uptake (VO₂) and carbon dioxide production (VCO₂) were also visually examined in participants classified as having EOV to determine whether oscillations were evident across multiple gas exchange measures.

### Physical Function and Perceived Fatigue

Physical function was characterized using comfortable and fast walking speeds, the 6-minute walk test, and the lower extremity Fugl-Meyer assessment. Perceived fatigue was assessed using the Patient-Reported Outcomes Measurement Information System (PROMIS) Fatigue T-score, with higher scores indicating greater perceived fatigue. Assessment procedures for the parent trial have been previously described.^12^

### Mortality Ascertainment

Vital status was ascertained for participants enrolled at the Kansas site. Mortality ascertainment was restricted to this site because existing IRB approval did not permit recontact of participants at the other sites.

### Statistics

Descriptive statistics were used to characterize demographic, clinical, physiological, and functional measures across the three ventilatory pattern classifications (no OB, intermediate OB, and EOV). Continuous variables are presented as means and standard deviations, and categorical variables as frequencies and percentages. Exploratory descriptive analyses were performed to further characterize walking limitations, ventilatory efficiency, and perceived fatigue across groups. Given the exploratory nature of this study and the small sample sizes within groups, no inferential statistical comparisons were performed. All analyses were conducted in SPSS (IBM SPSS Statistics 31.0.2.0).

## RESULTS

### Participant Characteristics

Data from baseline graded exercise testing were available for 48 of the 55 participants with chronic stroke enrolled in the parent trial. Technical issues prevented retrieval of the remaining raw data files (n=7) from one site. Participant demographic and clinical characteristics are presented in **Table 1**. Discernible ventilatory oscillations were observed in only one participant at rest. During exercise, OB was identified in 16 participants (33.3%), with 8 (16.7%) classified as EOV and 8 (16.7%) as having intermediate OB (**Figure 1A-C)**. The remaining 32 participants (66.7%) were classified as having no OB. In all eight participants classified as having EOV, oscillations were evident not only in VE but also in oxygen uptake and carbon dioxide production. Representative temporal patterns across these three measures for an individual with EOV are illustrated in **Figure 1D–F**.

**Figure 1.**
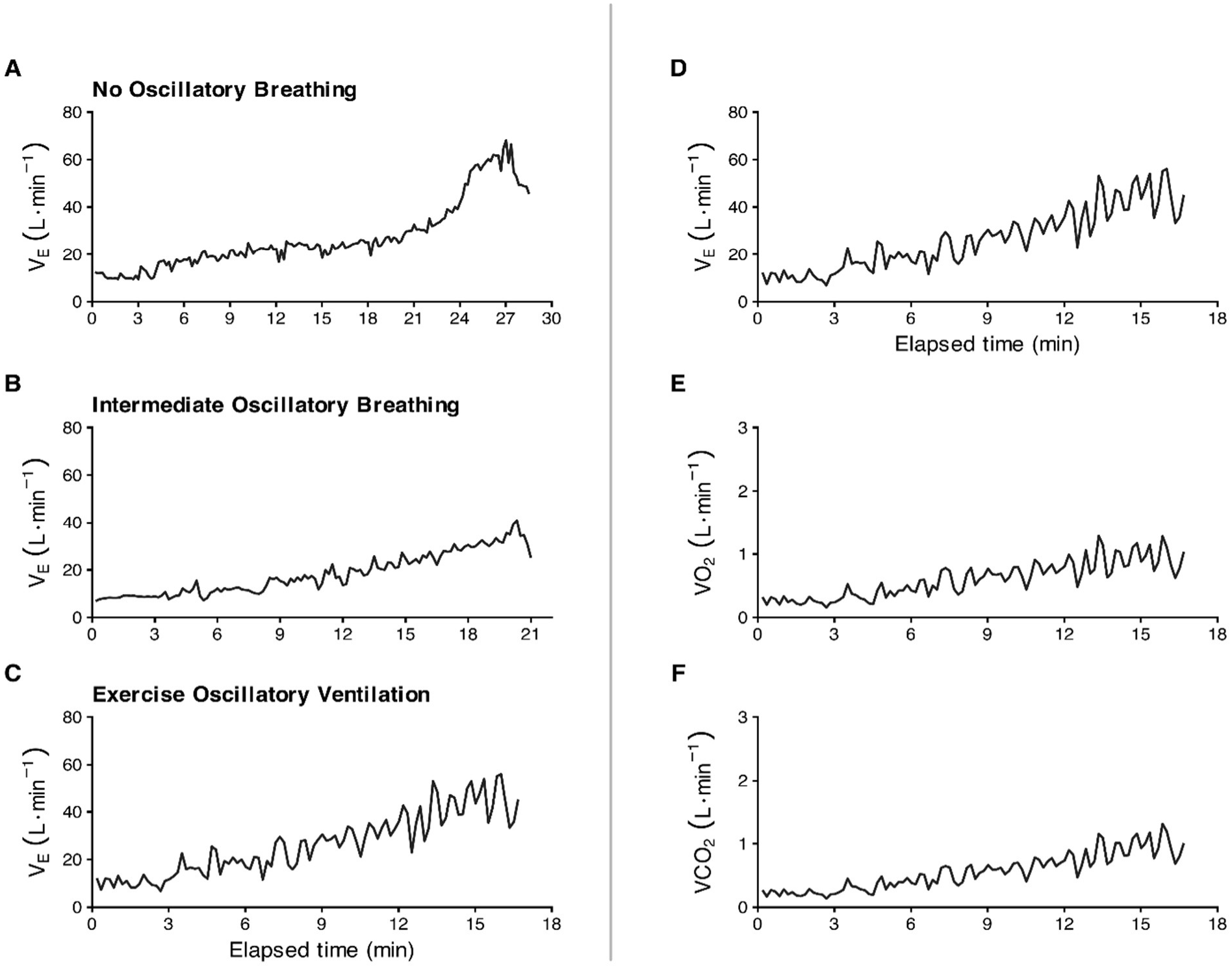
Representative ventilatory patterns during a graded exercise test in individuals with chronic stroke. Panels **(A–C)** illustrate the temporal responses of minute ventilation (VE) in three individual participants classified as having **(A)** no oscillatory breathing, **(B)** intermediate oscillatory breathing, and **(C)** exercise oscillatory ventilation (EOV). Panels **(D–F)** illustrate the presence of oscillations across multiple gas exchange measures in the same participant with EOV: **(D)** minute ventilation, **(E)** oxygen uptake, and **(F)** carbon dioxide production. The first 3 minutes of each tracing represent resting data collected before the onset of exercise. Breath-by-breath data were averaged using 10-second bins. VE, minute ventilation; VO₂, oxygen uptake; VCO₂, carbon dioxide production; L, liter; min, minute.

**Table 1.** Demographic and clinical characteristics.

| **Characteristic** | **No OB<br>(n=32)** | **Intermediate OB<br>(n=8)** | **EOV<br>(n=8)** |
|---|---|---|---|
| Age (years) | 64.3 ± 9.4 | 60.6 ± 6.9 | 61.4 ± 11.0 |
| BMI (kg·m<sup>-2</sup>) | 30.0 ± 5.4 | 28.0 ± 2.9 | 24.8 ± 3.1 |
| Time poststroke (years) | 2.6 ± 1.4 | 2.0 ± 1.2 | 2.6 ± 1.2 |
| Sex, n (%) |  |  |  |
| Male | 17 (53.1) | 8 (100) | 7 (87.5) |
| Female | 15 (46.9) | 0 (0) | 1 (12.5) |
| Race, n (%) |  |  |  |
| White | 23 (71.9) | 4 (50.0) | 7 (87.5) |
| Black or African American | 7 (21.9) | 3 (37.5) | 0 (0) |
| Asian | 1 (3.1) | 1 (12.5) | 1 (12.5) |
| American Indian | 1 (3.1) | 0 (0) | 0 (0) |
| Ethnicity, n (%) |  |  |  |
| Hispanic or Latino | 1 (3.1) | 0 (0) | 0 (0) |
| Not Hispanic or Latino | 31 (96.9) | 8 (100) | 8 (100) |
| Stroke type, n (%) |  |  |  |
| Ischemic | 20 (62.5) | 5 (62.5) | 7 (87.5) |
| Hemorrhagic | 12 (37.5) | 3 (37.5) | 1 (12.5) |
| Lesion location, n (%) |  |  |  |
| Cortical | 11 (36.7) | 5 (71.4) | 7 (87.5) |
| Subcortical | 21 (70.0) | 6 (85.7) | 4 (50.0) |
| Cerebellar | 4 (13.3) | 1 (14.3) | 0 (0) |
| Brainstem | 8 (26.7) | 2 (28.6) | 0 (0) |
| Medical history, n (%) |  |  |  |
| Hypertension | 28 (87.5) | 6 (75.0) | 5 (62.5) |
| Coronary artery disease | 0 (0) | 1 (12.5) | 1 (12.5) |
| Myocardial infarction | 1 (3.1) | 2 (25.0) | 0 (0) |
| Atrial fibrillation | 4 (12.5) | 0 (0) | 2 (25.0) |
| Chronic obstructive pulmonary disease | 6 (18.8) | 1 (12.5) | 1 (12.5) |
| Diabetes mellitus | 10 (31.3) | 4 (50.0) | 1 (12.5) |
| Medication use, n (%) |  |  |  |
| Insulin | 2 (6.3) | 0 (0) | 1 (12.5) |
| Beta-blockers | 13 (40.6) | 2 (25.0) | 5 (62.5) |
| Antihypertensives | 28 (87.5) | 6 (75.0) | 5 (62.5) |
| Statins | 31 (96.9) | 5 (62.5) | 7 (87.5) |
| Antidepressants | 17 (53.1) | 7 (87.5) | 6 (75.0) |
| Pain medications | 17 (53.1) | 3 (37.5) | 3 (37.5) |

*Values are mean ± standard deviation or n (%). Lesion location data were available for 45 participants (No OB, n=30; Intermediate OB, n=7; EOV, n=8). Lesion locations were not mutually exclusive. BMI, body mass index; OB, oscillatory breathing; EOV, exercise oscillatory ventilation; kg, kilogram; m, meter.*

Among participants with OB, 93.8% were male. A greater proportion of participants with OB had an ischemic stroke compared with those without OB (75.0% versus 62.5%). Among participants with available lesion location data (n=45), cortical involvement was more frequent in those with OB (80.0% versus 36.7%) and no participants with EOV had brainstem involvement. No participants had documented heart failure.

### Cardiorespiratory Fitness and Ventilatory Efficiency

Graded exercise responses are presented in **Table 2** and **Figure 2**. Peak oxygen uptake was 12.5±4.5, 15.2±5.6, and 12.6±4.7 mL·kg⁻¹·min⁻¹ in participants without OB, with intermediate OB, and with EOV, respectively. Mean values for VE, Vt, respiratory rate, heart rate, and respiratory exchange ratio at peak effort were generally comparable across the three groups. Mean exercise test duration was shortest in participants with intermediate OB (562.5±287.0 seconds), followed by participants with EOV (625.0±331.1 seconds) and those without OB (668.8±306.2 seconds). Mean VE/VCO₂ slopes were generally comparable across groups, with values of 37.6±8.8, 36.1±7.9, and 38.6±6.8 in participants without OB, with intermediate OB, and with EOV, respectively.

**Figure 2.**
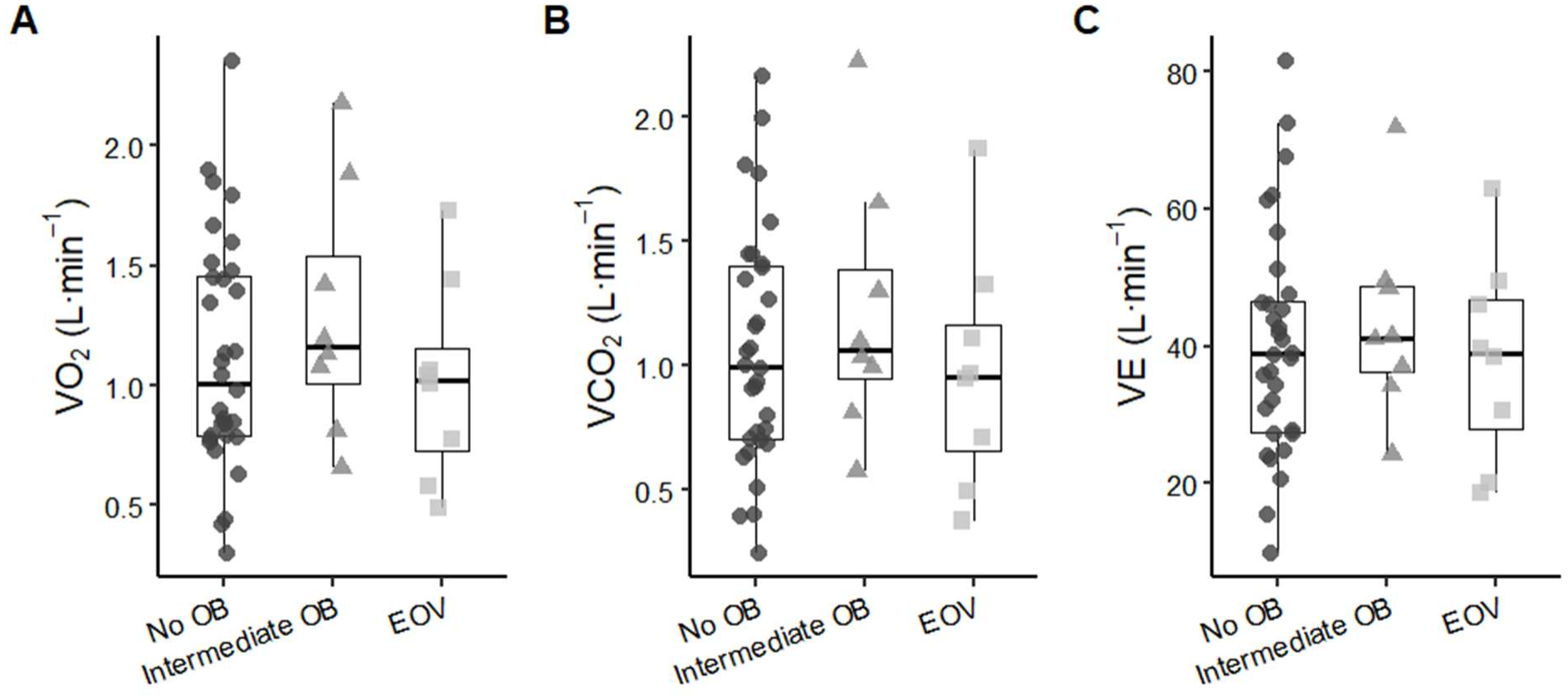
Ventilatory measures by ventilatory pattern group. Boxplots portraying the distribution of **(A)** VO_2_, **(B)** VCO_2_, and **(C)** VE by ventilatory pattern group. Individuals with no oscillatory breathing are represented by circles, intermediate oscillatory breathing by triangles, and exercise oscillatory ventilation by squares. OB, oscillatory breathing; EOV, exercise oscillatory ventilation; VO_2_, oxygen uptake; VCO_2_, carbon dioxide production; VE, minute ventilation; L, liters; min, minute.

**Table 2.** Cardiorespiratory fitness and ventilatory efficiency.

| **Characteristic** | **No OB (n=32)** | **Intermediate OB (n=8)** | **EOV (n=8)** |
|---|---|---|---|
| Relative VO<sub>2</sub>peak (mL·kg<sup>−1</sup>·min<sup>−1</sup>) | 12.5 ± 4.5 | 15.2 ± 5.6 | 12.6 ± 4.7 |
| Peak VO<sub>2</sub> (L·min<sup>−1</sup>) | 1.1 ± 0.5 | 1.3 ± 0.5 | 1.0 ± 0.4 |
| Peak VCO<sub>2</sub> (L·min<sup>−1</sup>) | 1.1 ± 0.5 | 1.2 ± 0.5 | 1.0 ± 0.5 |
| Peak minute ventilation (L·min<sup>−1</sup>) | 40.3 ± 16.5 | 43.4 ± 14.0 | 38.2 ± 15.0 |
| Peak tidal volume (L) | 1.3 ± 0.5 | 1.4 ± 0.3 | 1.3 ± 0.4 |
| Peak respiratory rate (breaths·min<sup>−1</sup>) | 32.7 ± 7.3 | 32.0 ± 5.1 | 30.0 ± 5.0 |
| Peak heart rate (beats·min<sup>−1</sup>) | 131.4 ± 27.0 | 133.1 ± 21.0 | 125.9 ± 22.0 |
| Peak Respiratory exchange ratio (VCO<sub>2</sub>/VO<sub>2</sub>) | 0.95 ± 0.11 | 0.95 ± 0.06 | 0.94 ± 0.09 |
| Exercise test duration (s) | 668.8 ± 306.2 | 562.5 ± 287.0 | 625.0 ± 331.1 |
| VE/VCO<sub>2</sub> slope | 37.6 ± 8.8 | 36.1 ± 7.9 | 38.6 ± 6.8 |

*Values are mean ± standard deviation. OB, oscillatory breathing; EOV, exercise oscillatory ventilation; VE, minute ventilation; VCO<sub>2</sub>, carbon dioxide production; VO<sub>2</sub>, oxygen uptake; mL, milliliter; kg, kilogram; min, minute; L, liter; s, seconds,*

### Physical Function and Perceived Fatigue

Measures of physical function and perceived fatigue are presented in **Table 3** and **Figure 3**. Participants with intermediate OB and EOV demonstrated lower mean comfortable walking speed (0.53±0.32 and 0.52±0.35 m·s^-1^, respectively) compared with participants without OB (0.70±0.30 m·s^-1^). Similar patterns were observed for fast walking speed and 6-minute walk distance. Mean 6-minute walk distance was 269.4±131.1 m in participants without OB, 194.4±115.2 m in participants with intermediate OB, and 197.8±156.8 m in participants with EOV. Lower extremity Fugl-Meyer scores were lower in participants with intermediate OB and EOV (19.5±5.9 and 21.9±3.8 points, respectively) than in those without OB (24.3±4.9 points). Mean PROMIS Fatigue T-scores were highest in participants with EOV (52.1±10.1), followed by those with intermediate OB (51.0±6.5) and those without OB (50.0±8.1).

**Figure 3.**
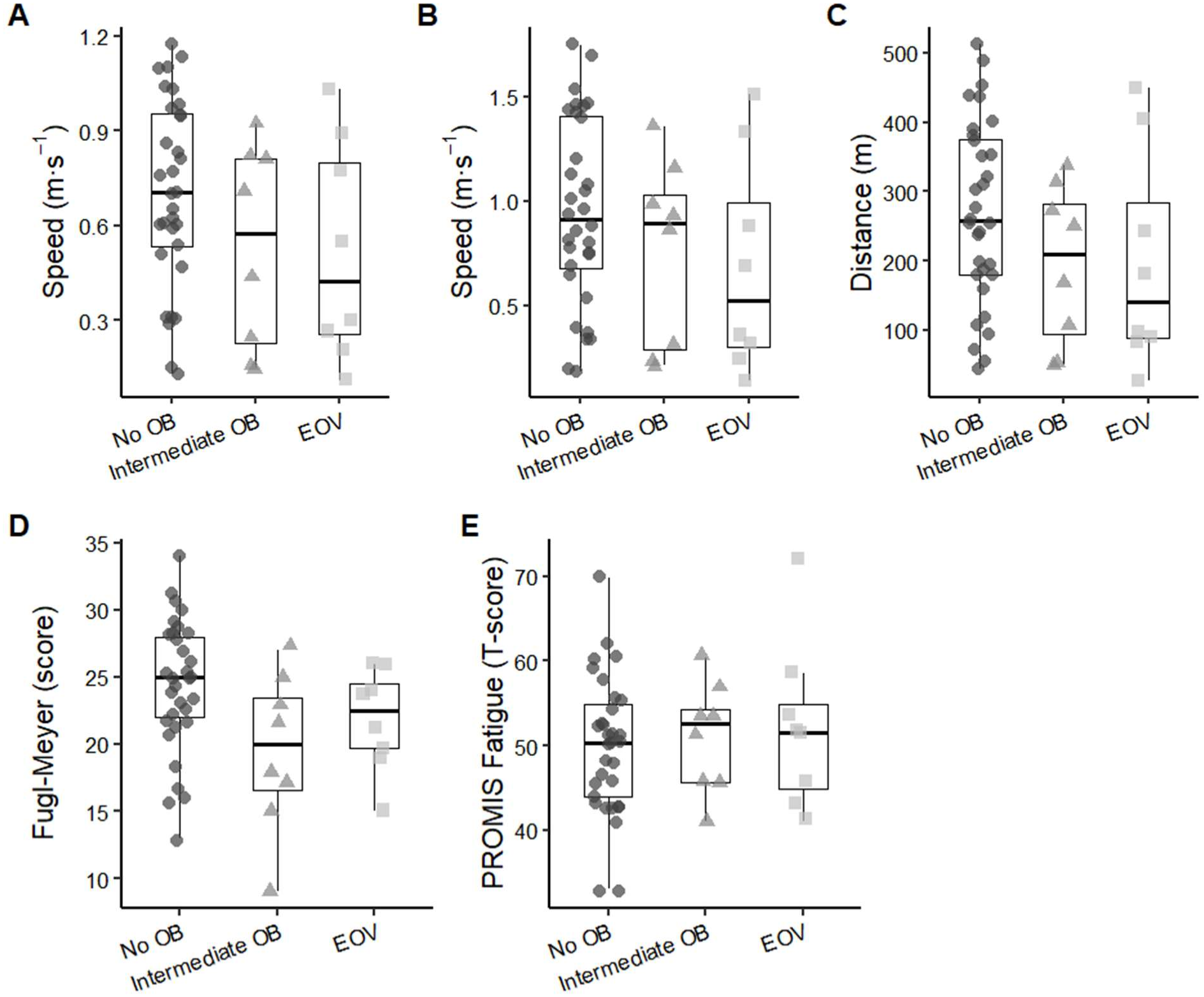
Physical function and perceived fatigue by ventilatory pattern group. Boxplots portraying the distribution of **(A)** comfortable gait speed **(B)** fast gait speed, **(C)** 6-minute walk test, **(D)** Fugl-Meyer score, and **(E)** PROMIS fatigue score by ventilatory pattern group. Individuals with no oscillatory breathing are represented by circles, intermediate oscillatory breathing by triangles, and exercise oscillatory ventilation by squares. PROMIS, Patient-Reported Outcomes Measurement Information System; OB, oscillatory breathing; EOV, exercise oscillatory ventilation; m, meter; s, second.

**Table 3.** Physical function and perceived fatigue.

| **Characteristic** | **No OB (n=32)** | **Intermediate OB (n=8)** | **EOV (n=8)** |
|---|---|---|---|
| Comfortable walking speed (m·s<sup>−1</sup>) | 0.70 ± 0.30 | 0.53 ± 0.32 | 0.52 ± 0.35 |
| Fast walking speed (m·s<sup>−1</sup>) | 0.95 ± 0.45 | 0.76 ± 0.45 | 0.68 ± 0.52 |
| 6-minute walk distance (m) | 269.4 ± 131.1 | 194.4 ± 115.2 | 197.8 ± 156.8 |
| Lower extremity Fugl-Meyer (score) | 24.3 ± 4.9 | 19.5 ± 5.9 | 21.9 ± 3.8 |
| PROMIS Fatigue T-score | 50.0 ± 8.1 | 51.0 ± 6.5 | 52.1 ± 10.1 |

*Values are mean ± standard deviation. OB, oscillatory breathing; EOV, exercise oscillatory ventilation; PROMIS, Patient-Reported Outcomes Measurement Information System; m, meter; s, second.*

In an exploratory analysis, comfortable walking speeds below 0.4 m·s^-1^ ^18^ were observed in 37.5% of participants with intermediate OB (3/8) and 50.0% of participants with EOV (4/8) compared with 18.8% of participants without OB (6/32). Similarly, 50.0% of participants with intermediate OB (4/8) and 62.5% of participants with EOV (5/8) walked less than 200 m during the 6-minute walk test compared with 37.5% of participants without OB (12/32). The coexistence of a VE/VCO₂ slope ≥40 and a 6-minute walk distance below 200 m was observed in 37.5% of participants with EOV (3/8), 37.5% of participants with intermediate OB (3/8), and 18.8% of participants without OB (6/32). In contrast, the proportion of participants with PROMIS Fatigue T-scores ≥60 was identical across groups (12.5%). Individual participant data further illustrated the heterogeneity of these clinical presentations. Among the six participants with OB exhibiting both ventilatory inefficiency and limited walking capacity, lower extremity Fugl-Meyer scores ranged from 15 to 25 and PROMIS Fatigue T-scores ranged from 41.0 to 72.4. The highest perceived fatigue score in the cohort (72.4) was observed in a participant with EOV who walked 84.0 m and had a lower extremity Fugl-Meyer score of 19. Collectively, these descriptive findings demonstrate that ventilatory instability and inefficiency coexisted with substantial limitations in walking capacity across varying degrees of motor impairment and perceived fatigue.

### Mortality

Vital status was ascertained for all 17 participants enrolled at the Kansas site, where 3 deaths were identified. Deaths occurred in 1 of 10 (10%) participants without OB, 0 of 3 (0%) participants with intermediate OB, and 2 of 4 (50%) participants with EOV.

## DISCUSSION

The principal finding of this study was the identification of an oscillatory breathing pattern during exercise in individuals with chronic stroke. One-third of participants demonstrated OB, with half of these participants exhibiting a ventilatory pattern consistent with EOV. Notably, none had documented heart failure, a condition in which EOV has been characterized.^13,14,16^ Despite generally comparable peak oxygen uptake across the three groups, participants with intermediate OB and EOV demonstrated distinct ventilatory patterns and lower walking capacity. The greater proportion of participants with cortical involvement among those exhibiting OB further raises the possibility that altered ventilatory regulation represents an underrecognized neurological consequence of stroke. These findings highlight the need to consider respiratory regulation when investigating the physiological mechanisms underlying exercise intolerance after stroke.

### Oscillatory Breathing After Stroke

Nearly six decades ago, Haas and colleagues described abnormalities in respiratory mechanics, pulmonary function, and ventilatory responses during walking in individuals with hemiplegia.^4^ These investigators proposed that respiratory dysfunction could contribute to the exercise intolerance encountered during stroke rehabilitation.

Subsequent investigations have documented alterations in Vt, respiratory rate, VE, and pulmonary gas exchange during exercise after stroke, including reduced Vt and VE at peak exercise and a greater reliance on respiratory rate to maintain ventilation during submaximal exercise.^5,7^ However, these investigations have largely focused on the magnitude of the ventilatory response rather than its temporal organization.

Evidence that stroke can alter the temporal organization of breathing is not limited to exercise. Central periodic breathing during sleep has been documented following acute ischemic stroke, including in individuals without overt cardiopulmonary dysfunction.^19^ Furthermore, during eupneic breathing, increased respiratory variability, altered nonlinear respiratory dynamics, and a waxing and waning ventilatory pattern have been observed following cerebral infarction in mouse models.^20^ More recent experimental work has also demonstrated impaired diaphragmatic excursion and asymmetric diaphragmatic motor activation following ischemic stroke.^21,22^ Together, these findings suggest that stroke can alter both respiratory patterning and respiratory motor output. ^21,22^ Our findings extend these preclinical observations to the clinical exercise setting by identifying recurrent ventilatory oscillations in individuals with chronic stroke.

EOV has traditionally been investigated in individuals with heart failure, where its presence has been associated with increased mortality and hospitalization and provides prognostic information beyond conventional cardiopulmonary exercise measures.^10,13,23-25^ However, whether classification criteria developed in populations with heart failure^13,14,16^ adequately characterize ventilatory instability in populations following neurological injury remains unknown. In individuals with heart failure, ventilatory oscillations have been described both at rest and during exercise.^26,27^ In contrast, only one participant in the present study exhibited ventilatory oscillations at rest, whereas 16 exhibited OB during exercise. This observation raises the possibility that the physiological demands of exercise unmask disturbances in ventilatory regulation after stroke that are not readily apparent at rest. Oscillations in oxygen uptake and carbon dioxide production accompanying ventilatory oscillations have also been described during exercise in individuals with heart failure.^28,29^ Similar oscillatory patterns were evident across all three measures in each participant with EOV in the present study. Whether these patterns arise from similar physiological mechanisms after stroke and in heart failure remains unknown.

The identification of intermediate OB in the present study highlights the potential value of further examining ventilatory patterns beyond a dichotomous classification of EOV. Participants with intermediate OB exhibited discernible, recurrent ventilatory oscillations that did not satisfy the magnitude, duration, or persistence criteria required for EOV. Thus, a binary EOV classification may obscure potentially meaningful subthreshold patterns of ventilatory instability. Further investigation is needed to determine whether these ventilatory patterns differ in their underlying mechanisms or have different implications for exercise tolerance, functional recovery, and long-term health outcomes after stroke.

### Neurological Contributions to Ventilatory Instability

An intriguing observation from the present study was the greater proportion of participants with cortical involvement in the EOV (87.5%) and intermediate OB (71.4%) groups compared with the no OB group (36.7%). Furthermore, although brainstem involvement was documented in both the no OB and intermediate OB groups, no participants in the EOV group had documented brainstem involvement. This pattern raises the possibility that disruption of supratentorial respiratory-control networks may contribute to ventilatory instability after stroke. Consistent with this possibility, central periodic breathing during sleep has been documented following unilateral supratentorial stroke in individuals without overt cardiopulmonary dysfunction, with lesions involving regions implicated in autonomic and volitional respiratory control including the insula, cingulate cortex, and thalamus, and has also been associated with larger cerebral hemispheric lesions following acute stroke.^19,30^ These observations provide clinical evidence that disturbances in respiratory regulation can occur following cerebral injury outside the brainstem and raise the question of whether related disturbances in respiratory regulation persist into the chronic phase of stroke and emerge under the physiological demands of exercise.

Exercise hyperpnea depends on the coordinated integration of multiple neural signals, including feedforward drive from supraspinal locomotor regions, input from group III/IV skeletal muscle afferents, and chemoreflex feedback related to arterial CO_2_ and pH.^31,32^ Stroke could disrupt one or more of these pathways or alter their integration. For example, greater supraspinal motor drive required to generate movement after stroke could augment central neurogenic respiratory drive,^33^ while altered skeletal muscle recruitment, perfusion, or fatigue could modify muscle afferent input from the exercising muscle.^34,35^ Alterations in chemoreflex control may also contribute to ventilatory instability after stroke, as heightened hypercapnic ventilatory responsiveness has been reported in stroke survivors with central sleep-disordered breathing.^36,37^ Experimentally increasing peripheral chemoreflex gain has also been shown to promote oscillatory breathing and respiratory oscillations, supporting a potential link between heightened chemosensitivity and ventilatory instability.^38^ Moreover, following distal middle cerebral artery occlusion in an Alzheimer’s disease mouse model, greater respiratory instability was observed alongside increased astrocyte reactivity within the retrotrapezoid nucleus, a brainstem region involved in central carbon dioxide chemosensitivity.^39^ Collectively, disruption or altered integration of these control mechanisms could impair the normally precise coupling between VE and metabolic demand and increase susceptibility to ventilatory instability. Whether these mechanisms contribute to EOV after stroke remains unknown.

### Ventilatory Efficiency During Exercise

Despite differences in the temporal characteristics of ventilation, peak oxygen uptake and conventional peak ventilatory measures were generally comparable across the three groups. Mean VE/VCO₂ slopes were also generally comparable and consistently high across groups. These observations highlight the limitations of relying exclusively on conventional summary measures to characterize cardiopulmonary function after stroke.

The greater ventilatory demand during submaximal walking described in 1967 remains relevant to these present observations.^4^ However, those findings primarily characterized the magnitude and metabolic cost of ventilation, whereas our findings raise additional questions regarding its regulation. The physiological responses occurring during submaximal exercise may be particularly relevant to stroke rehabilitation, as much of the physical activity performed during rehabilitation and daily life occurs below peak exercise capacity.

### Implications for Stroke Recovery and Rehabilitation

Exercise intolerance after stroke is often attributed to motor impairment, reduced cardiorespiratory fitness, and the increased metabolic cost of walking. Our findings raise the possibility that altered ventilatory regulation may represent an additional physiological constraint. Importantly, EOV is a powerful prognostic marker in heart failure, where its presence is associated with increased mortality and adverse cardiac outcomes. In our exploratory assessment of mortality at one participating site, two of four participants with EOV died during follow-up compared with one of ten participants without OB and zero of three participants with intermediate OB. Although these observations are based on a small subset of participants, they raise the question of whether EOV may have prognostic significance after stroke.

Participants with intermediate OB and EOV demonstrated generally lower walking capacity despite comparable peak oxygen uptake across groups. Although differences in motor impairment may partially explain these findings, individual participant data illustrated the coexistence of ventilatory instability, ventilatory inefficiency, and substantial walking limitations across varying degrees of motor impairment and perceived fatigue. Whether altered ventilatory regulation increases the physiological demands of sustaining physical activity after stroke remains unknown.

The potential implications of ventilatory dysregulation may extend beyond physical function. Central periodic breathing during sleep has been documented following supratentorial stroke in the absence of overt cardiopulmonary dysfunction, suggesting that cerebral injury can disrupt respiratory regulation beyond the brainstem.^19,37^ Emerging preclinical evidence linking respiratory dysfunction following cerebral ischemia to cognitive impairment raises additional questions regarding the implications of altered respiratory regulation for brain health after stroke.^8,39^ Whether ventilatory instability observed during sleep and exercise reflects shared disturbances in respiratory regulatory networks warrants investigation.

The emergence of OB during exercise raises the question of whether physiological constraints on physical activity after stroke remain underrecognized when functional limitations are viewed primarily through the lens of motor impairment. Although gait speed, strength, balance, and motor control are central to the assessment of stroke recovery, the ability to sustain movement also depends on the coordinated regulation of cardiovascular, respiratory, and metabolic systems. In the present study, ventilatory instability and inefficiency coexisted with substantial limitations in walking capacity across varying degrees of motor impairment. Whether altered ventilatory regulation represents an additional physiological constraint on physical activity and functional recovery after stroke warrants investigation.

### Strengths and Limitations

Strengths of this study include the use of graded exercise testing data obtained from three clinical research sites and independent visual assessment by three investigators blinded to participant characteristics, physiological and functional outcomes, and one another’s classifications. The availability of clinical, physiological, and functional measures permitted an initial exploration of the characteristics of individuals exhibiting different ventilatory patterns.

Several limitations warrant consideration. This was a secondary analysis of data from a clinical trial that was not designed to investigate ventilatory regulation after stroke. Neither arterial blood gas measurement nor end-tidal CO_2_ were available, limiting our ability to assess CO_2_ regulation during exercise or determine whether altered chemoreflex control contributed to the observed VE responses. The sample size, particularly within the intermediate OB and EOV groups, limited the ability to examine relationships among ventilatory patterns, lesion characteristics, and clinical outcomes. Accordingly, findings are descriptive and hypothesis-generating. Mortality ascertainment was restricted to one participating site, and the small number of deaths precludes determining whether EOV is associated with mortality after stroke.

Differences in sex distribution, body mass index, stroke type, motor impairment, medication use, and exercise test duration may have influenced the observations. The criteria used to identify EOV were derived from studies in individuals with heart failure and have not been specifically validated in individuals with stroke. The absence of a comparison group without stroke precludes determining whether OB occurs more frequently after stroke than in adults with similar age and cardiovascular risk profiles. Although, this limitation may be less relevant as prior heart failure studies reported no EOV in age-matched controls without cardiac dysfunction.^40^ Finally, participants completed a symptom-limited graded treadmill exercise test, but achieving maximal physiological exertion after stroke is challenging as motor impairment, balance deficits, and gait instability may limit exercise performance. The relatively low peak respiratory exchange ratios observed across groups suggest that maximal physiological exertion was generally not achieved. However, the emergence of ventilatory instability at these levels of exertion may be particularly relevant to the physiological demands encountered during rehabilitation and everyday physical activity.

### Conclusions

The identification of oscillatory breathing, including patterns consistent with EOV, during exercise after stroke highlights a previously underrecognized dimension of poststroke physiology beyond motor impairment. Exercise may unmask disturbances in physiological regulation that are not readily apparent at rest or captured by conventional peak exercise measures. Establishing the mechanisms and clinical significance of ventilatory instability may broaden our understanding of the physiological consequences of stroke and the factors that influence recovery.

## Data Availability

The data used in this secondary analysis are available through the NICHD Data and Specimen Hub (DASH; https://dash.nichd.nih.gov/). Deidentified participant-level data and the data dictionary are accessible to researchers upon approval of a proposed research use by the repository and execution of a data access agreement.

## Acknowledgments

None.

